# Boosted Spatial Regression for County-Level COVID-19 Case and Mortality Rates: Predictive Gains and the Role of Neighborhood Information

**DOI:** 10.64898/2026.12.23.26371374

**Authors:** Yida Bao, Tran Duc Le, Masuzyo Mwanza, Philippe Gaillard, Yongli Zhao, Tao Jiang, Yao Wei, Hoang Phuc Ha, Zheran Wang

## Abstract

**Background:** Recent advances in spatial regression allow gradient boosting to capture nonlinear associations between population characteristics and disease rates while retaining explicit measures of spatial dependence. To our knowledge, this is the first study to evaluate both boosted spatial autoregressive and boosted spatial error models for predicting county-level COVID-19 case and mortality rates in the United States. We examined whether boosting improved prediction, how estimates of spatial dependence changed, and when neighboring reports contributed to predictive accuracy.

**Methods:** We analyzed COVID-19 case and mortality rates in 3,106 US counties during 2020. We compared boosted spatial models with classical spatial regression and nonspatial machine learning models using five-fold cross-validation. We withheld randomly selected counties, entire states or spatial blocks and predicted rates for the same period. We assessed differences in mean absolute error using a paired state-level bootstrap. To quantify the contribution of neighboring reports, we varied the neighborhood input while holding each fitted spatial model fixed.

**Results:** Boosting reduced mean absolute error in all 12 primary comparisons with classical spatial models. Evidence of improvement was stronger for case rates than for mortality. Under a common maximum likelihood estimator, boosted models yielded smaller spatial coefficients in 59 of 60 paired comparisons. For reported case rates, the largest gains from boosting coincided with the smallest gains from neighboring reports across the three validation designs. Under spatial blocking, boosting reduced case-rate mean absolute error by 7.74% in the spatial autoregressive model and 10.43% in the spatial error model. Random forest achieved the lowest mean absolute error in five of six settings. Under spatial blocking, population-weighted mean absolute error was higher with neighboring reports for both boosted models and both outcomes.

**Conclusions:** Boosted spatial regression improved predictions over classical spatial models while preserving the ability to estimate spatial dependence. Greater gains from boosting can coincide with less predictive value from neighboring observations. For public health surveillance, the value of nearby reports should be evaluated under realistic geographic gaps and with attention to whether the priority is accuracy in county rates or local disease counts.

## 1 Background

When a county’s COVID-19 report is unavailable, public health researchers can estimate local disease burden from the county’s population characteristics and reports from nearby counties. In the United States, COVID-19 case and mortality rates clustered geographically [1]. Disease burden also varied with population density and social vulnerability [2–4]. Neighboring counties may have similar rates partly because they share demographic and socioeconomic characteristics. We examined whether boosting could improve predictions of both rates by allowing spatial regression models to learn nonlinear associations with county characteristics.

Two forms of spatial regression have been used to study COVID-19 across US counties [5, 6]. The spatial autoregressive model (SAR) links a county’s outcome to outcomes in neighboring counties. The spatial error model (SEM) allows errors to be correlated across neighboring counties after accounting for measured characteristics [7]. In their usual linear forms, both models assign a single slope to each predictor on the modeling scale. If the underlying association is nonlinear, the model may systematically overestimate rates in some counties and underestimate them in others. When counties with similar characteristics cluster geographically, these errors can form a spatial pattern [8].

Boosting offers a way to relax the constant-slope assumption. It builds a fitted relationship through a series of small updates [9, 10]. Recent work has extended boosting to models with a spatial lag and to models with spatially correlated errors [11, 12]. In a 2026 preprint, Geniaux presented a common framework for boosted SAR and boosted SEM, implemented in the R package spboost [13, 14]. Both models retain an explicit spatial coefficient. This allows us to examine how the estimated strength of spatial dependence changes when the model allows nonlinear associations with county characteristics.

US county studies have used random forests (RF) to forecast COVID-19 case counts and predict trends [15, 16]. Others have used RF to classify counties by disease burden [17, 18]. Extreme gradient boosting (XGBoost) has helped identify counties at risk of early outbreaks and rank indicators of social vulnerability [3, 4]. Studies also differ in how they use geography [19]. Some have included county coordinates as predictors [20]. Others have examined how the importance of mortality predictors varies across the country [21]. These studies provide useful benchmarks for prediction, but leave open how much boosting improves spatial regression when the availability of neighboring reports varies across regions.

For public health surveillance, the geographic extent of a reporting gap matters. Ak et al. used a Gaussian process to predict cases and deaths in counties held out within each state [22]. Under this design, a county with no available report may still have several neighbors with data. When reports are unavailable across an entire region, even the nearest observations may come from distant communities. Validation should reflect these differences in geographic coverage [23, 24].

Improved predictive accuracy raises a further question. How much do neighboring reports contribute to that improvement? Spatial dependence can influence prediction at two stages. During model fitting, it can alter the estimated relationships between county characteristics and disease rates. During prediction, the model can draw directly on observed rates or residuals from nearby counties [25]. A comparison with nonspatial gradient boosting (GB) captures both contributions. Distinguishing them allows us to assess the predictive value of neighborhood information after accounting for nonlinear covariate relationships.

We extended our earlier study of reported COVID-19 cases [6] to out-of-sample prediction of case and mortality rates in 3,106 US counties. To our knowledge, this is the first joint evaluation of boosted SAR and boosted SEM for these two COVID-19 outcomes at the US county level.

We simulated gaps in surveillance by withholding reports from randomly selected counties, entire states or spatial blocks. We estimated rates for the same period using each county’s characteristics and reports from the remaining counties.

We first evaluated whether boosting improved the predictive accuracy of SAR and SEM across these geographic settings and compared their performance with GB, RF and XGBoost. We then examined how boosting changed estimates of spatial dependence and whether these changes persisted under a common estimation method. Finally, we assessed when and where neighboring reports improved prediction and how population weighting affected their estimated contribution.

Figure 1 summarizes the study design.

**Fig. 1.**
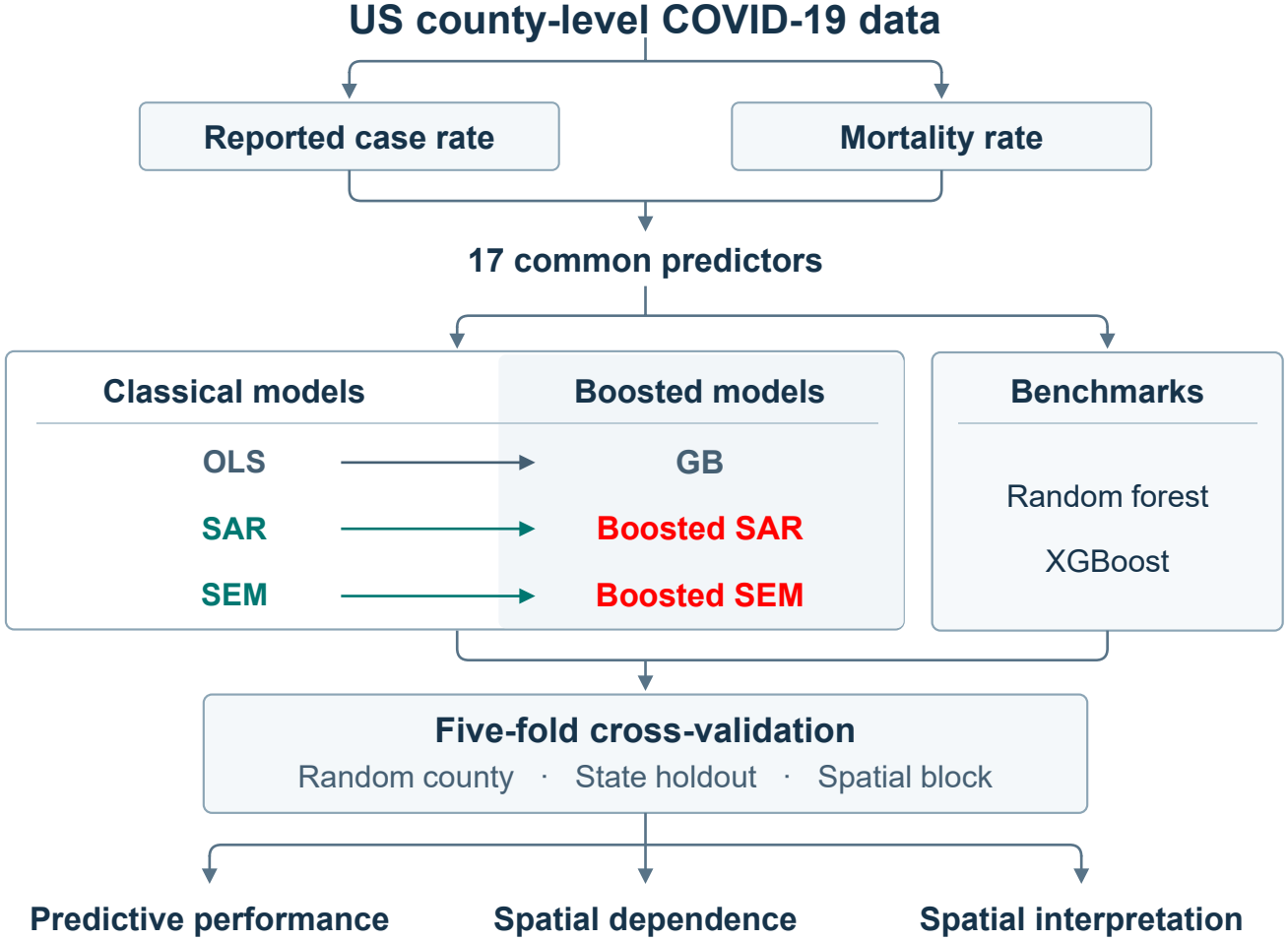
Study design for evaluating boosted spatial regression in 3,106 US counties. Horizontal arrows pair each classical model with its boosted counterpart. We analyzed the two outcomes separately using the same 17 predictors and the same folds within each validation design. OLS, ordinary least squares. GB, gradient boosting. SAR, spatial autoregressive model. SEM, spatial error model.

## 2 Materials and Methods

### 2.1 Study population, outcomes and covariates

We assessed whether boosting improved spatial predictions of COVID-19 case and mortality rates in US counties. In this cross-sectional study, we withheld reports from selected counties. We then estimated their rates using county characteristics and reports from other counties during the same period.

We used the county database compiled by Haratian et al. [26] and followed the data preparation procedures described by Bao et al. [6]. The earlier study examined geographic variation in reported cases. Here we evaluated predictions in held-out counties and added mortality as a second outcome. Both outcomes covered 1 March through 16 September 2020. The source database drew daily case and death counts from USAFacts [26]. Annual county summaries from the National Centers for Environmental Information supplemented incomplete weather records [6, 27].

Of the 3,142 counties and county equivalents, 3,107 were located in the 48 contiguous states. The study excluded Alaska, Hawaii and Washington, DC. We also excluded Lexington city, Virginia, because its weather records were incomplete.

The remaining 3,106 counties included 10 with no reported cases, 543 with no reported deaths and 692 with fewer than 10,000 residents. These groups could overlap. We imposed no minimum population or event count.

For each outcome, we divided the cumulative count by the county population and multiplied by 100,000. We modeled each rate *y_i_* separately as *z_i_* = log(1 + *y_i_*). This transformation retained zeros and reduced the influence of very high rates on the fitting scale. The fixed transformation also ensured a common modeling scale across methods and validation folds without introducing an additional parameter. Both analyses used the same 17 covariates. Demographic measures included population size, population density and the proportions of female residents and residents aged 65 years or older. Socioeconomic measures included median household income, gross domestic product (GDP) per capita and two indicators of educational attainment. Other measures covered health insurance, diabetes, smoking, hospital and intensive care beds, distance to an airport, meat processing plants, temperature and precipitation.

We took natural logarithms of population, density, income, GDP per capita and airport distance. We used log(1 + *x*) for meat processing plant counts and each measure of beds per 1,000 residents (Table S1). Neither outcome served as a predictor of the other in the primary analysis. Figures S1 and S2 show predictor correlations and outcome distributions, respectively.

### 2.2 Geographic cross-validation and spatial weights

We used three five-fold designs to represent these differences in geographic coverage [23]. All models and both outcomes shared the same folds within each design (Fig. 2). For *state holdout validation*, we processed states in random order. We assigned each state to the fold with the fewest counties so far. For *random county validation*, we shuffled those fold labels across counties. This dispersed the test counties while preserving fold sizes. For *spatial block validation*, we projected county coordinates onto the unit sphere and applied *k*-means with five centers and 15 random starts. We used one partition per design and formed all partitions without using outcomes.

**Fig. 2.**
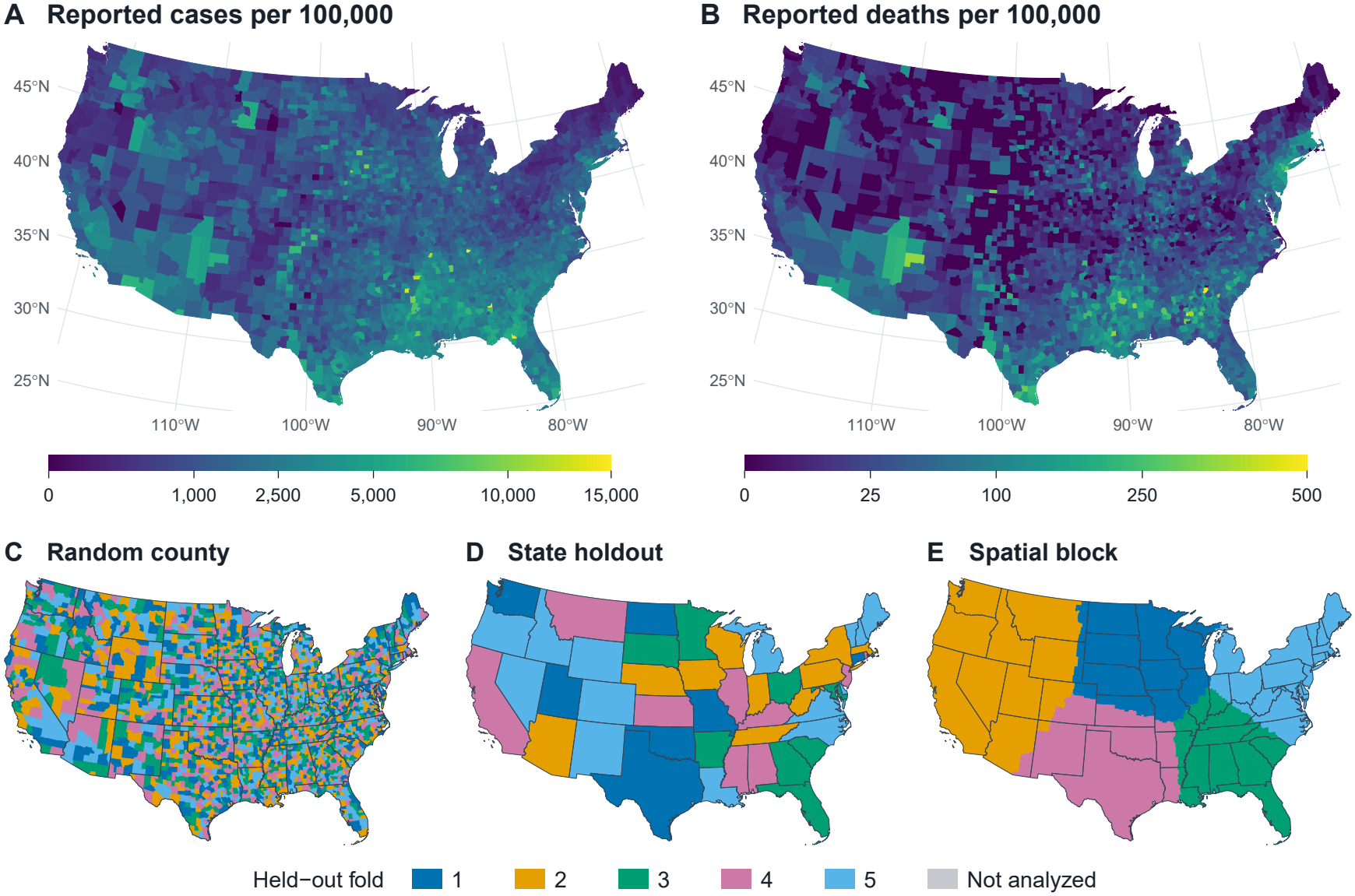
Geographic distributions of COVID-19 outcomes and cross-validation designs. Panels A and B show reported cases and deaths per 100,000 residents from 1 March through 16 September 2020. Colors in panels C–E identify the five folds for random county, state holdout and spatial block validation. Each color marks the counties held out together in one round.

Each fold served once as the test set. We standardized predictors using training means and standard deviations and applied the same scaling to the test counties. We rebuilt the spatial weights in each split. For every training county, *W* assigned weight 1*/*6 to each of its six nearest other training counties. For every test county, *V* assigned the same weights to its six nearest training counties. We ranked neighbors by great-circle distance. Both matrices had unit row sums. No test county supplied a case rate, mortality rate or residual to any other county during prediction.

### 2.3 Classical and boosted spatial regression models

The two spatial models use different information from nearby counties. The spatial autoregressive model (SAR) uses the transformed outcome itself. The spatial error model (SEM) uses the part of the transformed outcome left unexplained by the covariates. Let *g* denote the covariate component in either

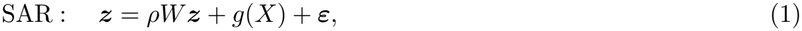

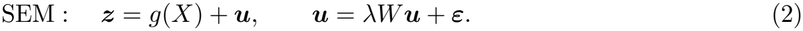

Here ***z*** contains the transformed training rates, *X* contains the covariates and ***ε*** denotes the innovations. The parameters *ρ* and *λ* describe dependence in the outcome and the errors, respectively.

In the classical models, the covariate component takes the linear form 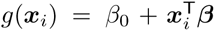. This specification assumes a constant slope for each covariate on the transformed outcome scale. Such an assumption may be restrictive in population health studies. For example, an increase in population density may have a stronger association with mortality at low densities than at high densities.

Boosted SAR and SEM allow these relationships to vary across the observed covariate range while retaining their respective spatial dependence structures [13, 14]. In both spatial models, we replaced the linear covariate component *g* with a boosted additive function *f*,

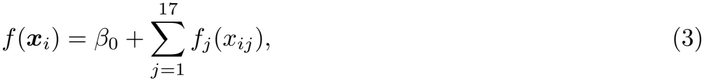

where each *f_j_* represents a potentially nonlinear relationship between a county characteristic and the transformed outcome.

In boosted SAR, the additive function describes variation associated with county characteristics alongside the spatial lag of the outcome. In boosted SEM, it describes the systematic component of the outcome, while spatial dependence operates through the remaining errors. Both models retain an explicit spatial parameter, allowing us to examine how estimates of spatial dependence change when the covariate relationships become more flexible.

This distinction is particularly relevant when county characteristics are themselves geographically clustered. A linear model may leave spatially structured variation in the residuals if it fails to capture a nonlinear association. Allowing for such associations may therefore change the estimated spatial dependence, even when the neighborhood structure remains unchanged [13].

We estimated the additive functions using component-wise gradient boosting with penalized cubic B-splines [10]. Each covariate contributed one candidate base learner. At each iteration, the algorithm fitted the candidate learners to the negative gradient of the loss and selected the learner that provided the best fit. It then updated the current prediction by adding a fraction of the selected learner’s fitted values.

A covariate could be selected repeatedly, allowing its fitted relationship to develop gradually. Covariates that contributed little to prediction could remain unselected. Each base learner had four degrees of freedom. For each covariate, we selected the largest knot count in {12, 8, 6, 4, 3, 2, 1} that yielded a full-rank spline basis in the training data.

We used a learning rate of 0.1 and 150 boosting iterations in the primary analysis. The learning rate controls the size of each update, while the number of iterations regulates the complexity of the fitted functions. In nested cross-validation, we selected the stopping point from 80, 150 or 250 iterations.

We fitted the classical spatial models using spatialreg, the nonspatial additive models using mboost, and the boosted spatial models using spboost [7, 10, 14].

To visualize the fitted relationships, we varied one covariate at a time while holding the others at their medians. We evaluated the 1st through 99th sample percentiles, excluding values outside each training fold’s range. Each curve shows the change in the fitted covariate component relative to its value at the median (Fig. S11). These curves exclude the spatial term.

### 2.4 Nonspatial regression and machine learning benchmarks

Ordinary least squares (OLS) and nonspatial gradient boosting (GB) provided a parallel comparison without a spatial term. GB used the same spline specification, learning rate and stopping rule as the boosted spatial models. It therefore provided the closest nonspatial comparison for assessing the contribution of neighborhood information.

Random forest and XGBoost allowed nonlinear relationships and interactions among predictors [28, 29]. The forest used 500 trees, eight candidate predictors per split and a minimum node size of five. XGBoost used squared-error loss, 150 rounds, a maximum depth of three and a learning rate of 0.05. Each round sampled 80% of rows and 80% of predictors. All eight models shared the county covariates. Only the spatial models also used nearby observations at prediction time (Table 1). Table S2 gives the tuning grids.

**Table 1.** Model specifications and neighborhood inputs in the primary analysis.

| **Model group** | **Model** | **Covariate function** | **Neighborhood input** | **Spatial parameter** |
|---|---|---|---|---|
| Nonspatial | OLS | Linear | None | — |
|  | GB | Boosted splines |  | — |
| Spatial lag | SAR | Linear | Mean of *z<sub>j</sub>* | *ρ* (MLE) |
|  | Boosted SAR | Boosted splines |  | *ρ* (CFE) |
| Spatial error | SEM | Linear | Mean residual | *λ* (MLE) |
|  | Boosted SEM | Boosted splines |  | *λ* (CFE) |
| Tree models | Random forest | Averaged trees | None | — |
|  | XGBoost | Boosted trees |  | — |

Neighborhood means use the six nearest training counties with equal weights. For training county *j*, *z<sub>j</sub>* = log(1 + *y<sub>j</sub>*) and the residual is *z<sub>j</sub>* − $\widehat{g}$(***x**<sub>j</sub>*). MLE denotes maximum likelihood estimation and CFE denotes closed-form estimation.

### 2.5 Predictive performance and paired comparisons

We converted predictions to nonnegative rates using *ŷ_i_* = exp*{*max(0*, ẑ_i_*)*} −* 1. We applied the same back-transformation to all models without a correction for retransformation bias. Within each design, we pooled one out-of-fold prediction per county. Our primary measure was mean absolute error (MAE) in cases or deaths per 100,000 residents, with equal weight assigned to each county.

For each pair (OLS and GB, SAR and boosted SAR, SEM and boosted SEM), we calculated

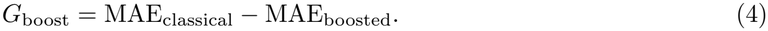

A positive value indicates lower error with boosting. We expressed relative gains as a percentage of the classical model’s MAE. We subtracted the OLS-to-GB gain from each spatial gain to assess whether boosting helped more in the spatial models (Table S4).

We used a paired state-level bootstrap [30]. Each of 1,999 replicates sampled 48 states with replacement and retained all counties each time a state was drawn. We averaged the paired differences in absolute error across these counties. The 2.5th and 97.5th percentiles gave pointwise 95% intervals. We held predictions fixed, so the intervals reflect variation in state composition and exclude uncertainty from refitting.

Secondary measures included root mean squared error, root mean squared logarithmic error, mean signed error (prediction minus observation) and population-weighted mean absolute error (WMAE). Equal county weights give each geographic unit the same influence on model evaluation. Population weighting gives greater influence to errors in more populous counties. For county population *N_i_*, we calculated

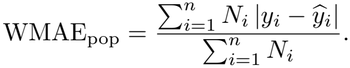

Both measures evaluate county-level rates. Population-weighted MAE does not measure individual prediction error. We calculated *R*^2^ relative to the pooled observed mean. Negative values indicate worse performance than that benchmark. We measured spatial autocorrelation of signed errors with Moran’s *I* [31], linking each county to its six nearest neighbors in the full sample (Fig. S10).

### 2.6 Comparison of spatial dependence estimates

We fitted classical SAR and SEM using maximum likelihood estimation (MLE). For the boosted spatial models, we used closed-form estimation (CFE), which estimates the spatial parameter through auxiliary regressions without evaluating the spatial log determinant [13, 14, 32]. This approach reduces the computational demands of repeated spatial model fitting during cross-validation.

Because the primary comparison involved changes in both the covariate function and the spatial estimator, we examined whether the observed differences persisted under a common estimation method. We refitted boosted SAR and SEM using profile maximum likelihood, with two-stage acceleration disabled and 150 boosting iterations throughout the likelihood search and final fit.

Within each training fold, we compared the classical estimate with both boosted estimates of *ρ* for SAR and *λ* for SEM. The 60 paired comparisons covered two outcomes, three validation designs, five folds and two model structures. We treated these comparisons as descriptive because the training sets overlapped. We also compared pooled MAE between the two estimation methods (Tables S5a–b and Fig. S9).

### 2.7 Decomposition of predictive gains

A boosted spatial model can outperform GB even if its local correction increases prediction error. To distinguish these possibilities, we predicted each held-out county twice with the same fitted spatial model. We changed only the neighborhood input.

Let *T* denote the training counties and *v_ij_* the weight that test county *i* assigns to training county *j*. Spatial predictions depend on which outcomes are available at prediction time [25]. We allowed information to flow only from training counties to test counties. Writing *f̂_i_* = *f̂*(***x****_i_*) for the fitted covariate component of the respective model, the full predictions were

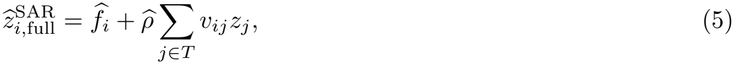

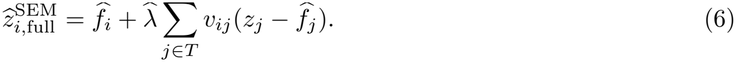

For the classical models we used the corresponding fitted linear predictor. Consider a neighboring county with high mortality. If its covariates predict that level well, it contributes a high transformed rate to the SAR average but only a small residual to the SEM average.

For the SAR reference prediction, we replaced the local mean by the training mean *z̅_T_*. This retained the overall level of the spatial term while removing local variation. For SEM, we set the residual correction to zero. Both references retained the fitted covariate function and spatial parameter. We converted the full and reference predictions to rates separately before evaluating errors.

Let *E* denote MAE on the original rate scale. With independently fitted GB as the common benchmark, we decomposed the net gain as

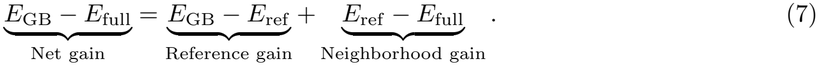

The reference gain includes differences learned during fitting and any retained reference term (Table S6). It cannot be attributed to nonlinearity alone. The neighborhood gain measures the value of replacing that reference with local information at prediction time. For each county, we subtracted the full prediction’s absolute error from the reference prediction’s absolute error. On the maps, positive values show where local information helped. The unweighted average across counties equals the primary neighborhood gain. We also calculated population-weighted neighborhood gains by applying the same population weights to the reference and full prediction errors. These contrasts describe predictive accuracy and cannot establish transmission between counties.

### 2.8 Sensitivity analyses

We repeated the analysis with four or eight neighbors. In a separate analysis, we estimated the Yeo–Johnson transformation parameter within each training fold over [0, 2] [33]. To assess sensitivity to tuning, we added three inner folds to each outer training set. The inner folds followed the outer geographic design. We selected the settings with the lowest pooled inner MAE and refitted each model on the outer training set. A separate mortality model added the county’s concurrent log-transformed case rate. Supplementary comparisons included geographically weighted regression and our adaptation of GWRBoost [34, 35]. These local fits used an adaptive bisquare kernel. The boosted version repeatedly smoothed residuals at the same bandwidth (Figs. S3–S8).

We compared neighborhood gains by population size, presence of reported events and observed disease burden. After prediction, we classified a county as high burden if its observed rate reached the training fold’s 90th percentile. We flagged test values outside the training range of any predictor and checked the effect of clipping negative predictions. Separate generalized additive models related gains to distances from the nearest and sixth-nearest training counties. We adjusted for population size, density and fold. Finally, we repeated scoring with population weights and omitted one state or test fold at a time without refitting (Tables S7–S10 and Figs. S12–S14).

## 3 Results

Across the 3,106 US counties, the median cumulative COVID-19 rates were 1,339.2 reported cases and 22.54 deaths per 100,000 residents (Table S1). Both rates were high in parts of the Southeast, with additional concentrations of high mortality along the northeastern seaboard (Fig. 2A–B).

Geographic separation between training and test counties increased across the three validation designs (Fig. 2C–E). The median distance to the nearest training county was 36.4 km under random county validation, 96.0 km under state holdout and 318.5 km under spatial blocking. Under spatial blocking, 1,634 counties (52.6%) had no training county within 300 km.

### 3.1 Predictive gains from boosting

Boosted SAR and boosted SEM reduced mean absolute error (MAE) relative to their classical counterparts in all 12 primary comparisons (Fig. 3). For reported case rates, relative reductions in MAE increased with geographic separation. From random county validation to spatial blocking, the reductions rose from 2.76% to 7.74% for SAR and from 2.53% to 10.43% for SEM. For mortality, the reductions varied less across validation designs, ranging from 2.39% to 4.71% across both models.

**Fig. 3.**
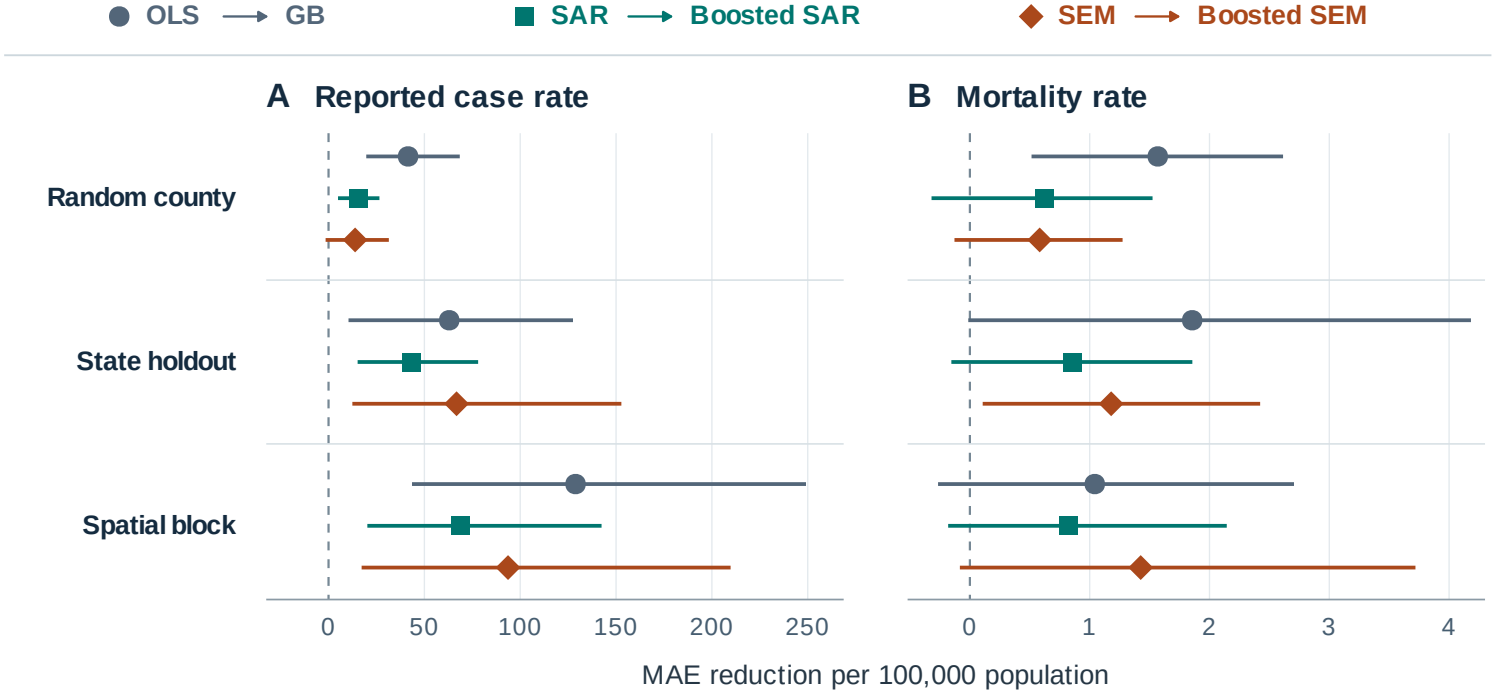
Predictive gains from boosting across regression structures and validation designs. Points show the reduction in mean absolute error for reported case rates (A) and mortality rates (B) per 100,000 residents. Positive values favor the boosted model. Horizontal bars show pointwise 95% intervals from 1,999 paired state-level bootstrap samples with predictions held fixed. The dashed vertical line indicates equal predictive error.

The evidence for improvement was stronger for case rates. Five of the six paired bootstrap intervals lay entirely above zero, compared with one of six for mortality. The largest relative gain occurred for boosted SEM under spatial blocking. Its MAE fell by 93.65 cases per 100,000 (95% interval 17.26 to 209.76).

Across the primary analysis and four sensitivity settings, the boosted spatial models had lower MAE in 58 of 60 paired comparisons (Figs. S3–S5). Both exceptions involved SEM under random county validation with the Yeo–Johnson transformation.

Nonspatial gradient boosting (GB) also improved on ordinary least squares (OLS) in all six settings. The reduction in MAE from OLS to GB exceeded the corresponding gain in spatial regression in 10 of 12 comparisons. In the other two, the intervals for the difference in gains included zero (Table S4). We found no consistent evidence that spatial regression benefited more from boosting than nonspatial regression.

### 3.2 Predictive performance relative to machine learning benchmarks

Boosted SEM achieved the lowest MAE for reported case rates under random county validation. Its MAE was 534.2 cases per 100,000, compared with 544.1 for boosted SAR and 563.6 for random forest. Random forest achieved the lowest MAE in the other five combinations of outcome and validation design (Table 2).

**Table 2.** Mean absolute error by outcome and validation design.

|  | Reported case rate |  |  | Mortality rate |  |  |
| Model | Random county | State holdout | Spatial block | Random county | State holdout | Spatial block |
|---|---|---|---|---|---|---|
| Boosted SAR | 544.1 | 686.2 | 819.7 | 23.71 | 25.94 | 27.85 |
| Boosted SEM | **534.2** | 676.3 | 804.2 | 23.81 | 26.44 | 28.87 |
| Random forest | 563.6 | **648.9** | **761.8** | **22.43** | **24.13** | **25.72** |
| XGBoost | 604.7 | 693.2 | 796.0 | 23.17 | 24.46 | 26.00 |
| GB | 665.4 | 741.2 | 872.1 | 25.94 | 27.64 | 28.94 |
| SAR | 559.5 | 729.4 | 888.4 | 24.34 | 26.79 | 28.68 |
| SEM | 548.1 | 743.1 | 897.9 | 24.39 | 27.61 | 30.30 |
| OLS | 706.9 | 804.1 | 1,001.0 | 27.51 | 29.49 | 29.98 |

Errors are in cases or deaths per 100,000 residents. Each county contributed one out-of-fold prediction per design and received equal weight. Bold indicates the lowest MAE in each column. Figure S6 gives the corresponding results for geographically weighted models.

Both boosted spatial models achieved lower MAE than GB in all six settings. They also outperformed XGBoost for case rates under random county and state holdout validation. For mortality, XGBoost performed better than either boosted spatial model across all three designs.

Predictive performance declined as geographic separation increased. Moving from random county validation to spatial blocking increased case-rate MAE by approximately 51% for both boosted spatial models (Fig. S7). For mortality, predictive *R*^2^ fell to *−*0.014 for boosted SAR and *−*0.092 for boosted SEM. Both models had larger squared errors than a constant prediction based on the pooled mean (Tables S3a–b).

All eight primary models underestimated both case and mortality rates on average in each validation design. Under spatial blocking, mean signed errors for boosted SAR, boosted SEM and random forest were *−*335.4, *−*299.1 and *−*281.3 reported cases per 100,000, respectively. The corresponding errors for mortality were *−*16.97, *−*15.62 and *−*16.80 deaths per 100,000 (Tables S3a–b).

Spatial autocorrelation in prediction errors also increased. For case rates, Moran’s *I* rose from 0.087 to 0.465 for boosted SAR and from 0.077 to 0.466 for boosted SEM (Fig. S10).

We next examined how boosting changed estimated spatial dependence and how neighborhood information contributed to the observed differences in predictive accuracy.

### 3.3 Changes in estimated spatial dependence

Boosted SAR and boosted SEM generally yielded smaller estimates of spatial dependence than their classical counterparts. The size of the difference depended on the estimator. Figure 4 compares the two estimation procedures available in spboost [14]. The classical maximum likelihood estimates remain the same in both panels.

**Fig. 4.**
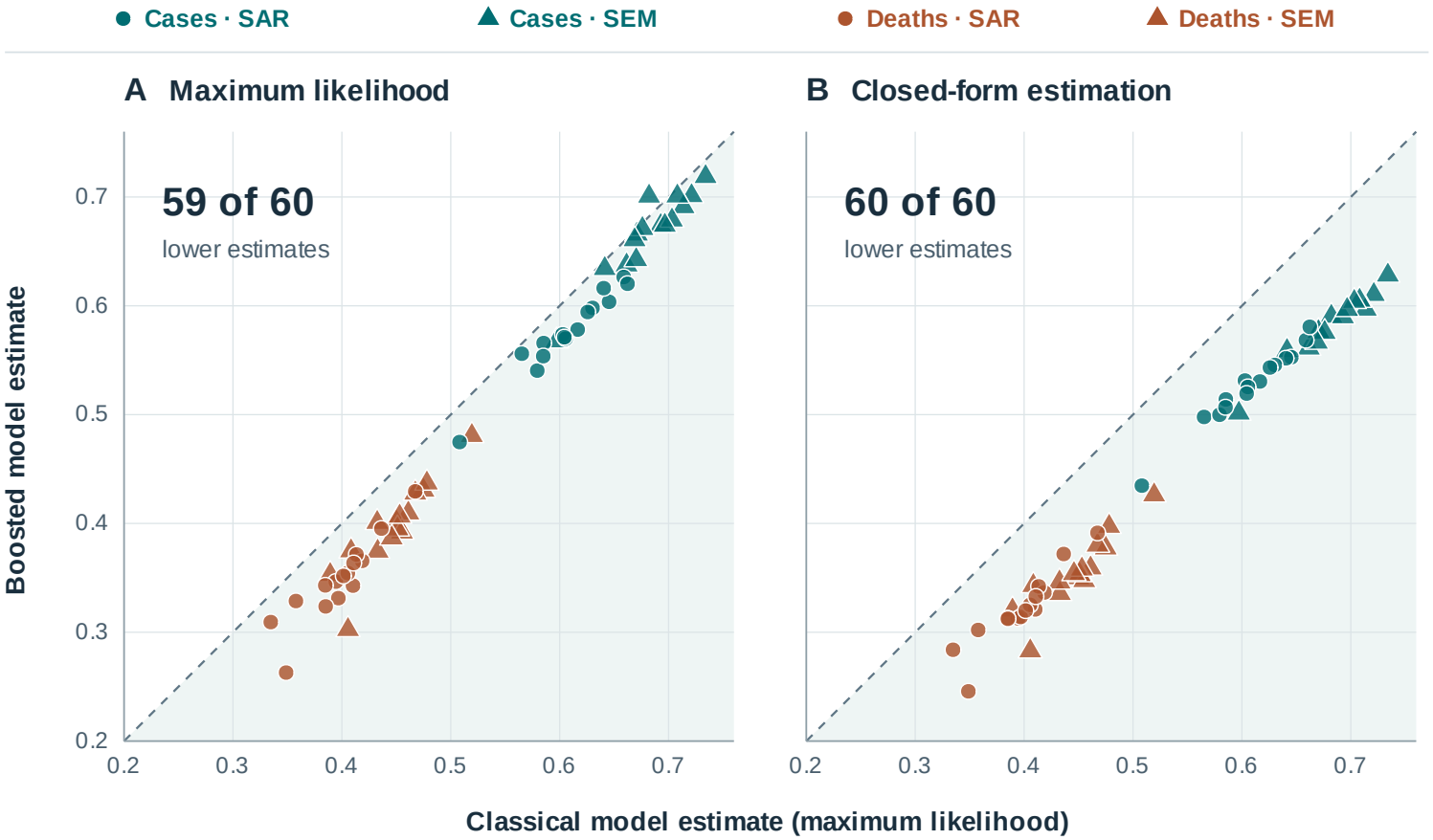
Comparison of spatial dependence estimates between classical and boosted models. Each point pairs estimates of *ρ* for SAR or *λ* for SEM from the same training fold. Classical models used maximum likelihood in both panels. Boosted models used profile maximum likelihood (A) or closed-form estimation (B). Points below the diagonal indicate smaller estimates in the boosted models. Each panel contains 60 paired comparisons.

With maximum likelihood estimation (MLE) for both members of each pair, the boosted estimate was lower in 59 of 60 comparisons (Fig. 4A). The sole exception occurred in one state holdout fold for case rates. In that fold, *λ̂* rose from 0.6821 in classical SEM to 0.7007 in boosted SEM. All estimates of *ρ* and *λ* remained positive. Because the training sets overlapped, these counts are descriptive.

With closed-form estimation (CFE) for the boosted models, the estimates were lower in all 60 comparisons (Fig. 4B). Using MLE for both members of each pair narrowed the absolute gap in every comparison. For example, under spatial blocking, the median paired gap in *λ̂* for case rates fell from 0.0959 to 0.0153. For mortality, it fell from 0.0973 to 0.0445 (Tables S5a–b).

Prediction errors were less sensitive to the choice of spatial estimator. Switching the boosted models from CFE to MLE changed pooled MAE by at most 2.07% (Fig. S9). The largest change occurred for boosted SEM under random county validation, where case-rate MAE fell from 534.20 to 523.13 per 100,000. Under either estimator, both boosted spatial models retained lower MAE than their classical counterparts across all three designs and both outcomes.

The three spline-based boosting models also differed in how they represented county characteristics. Although GB, boosted SAR and boosted SEM shared the same spline specification, their fitted covariate functions differed (Figs. S11a–b). For example, above the median population density, the fitted mortality curve rose more steeply for GB than for either boosted spatial model. These differences were already present in the fitted covariate component, before local observations were introduced at prediction time. The magnitude of the fitted spatial coefficient alone does not indicate whether neighboring observations improve predictions for held-out counties.

### 3.4 Decomposition of predictive gains relative to gradient boosting

For case rates, both spatial models gained the most from boosting under spatial blocking. Yet this was where they gained the least from using neighboring observations (Fig. 5A).

**Fig. 5.**
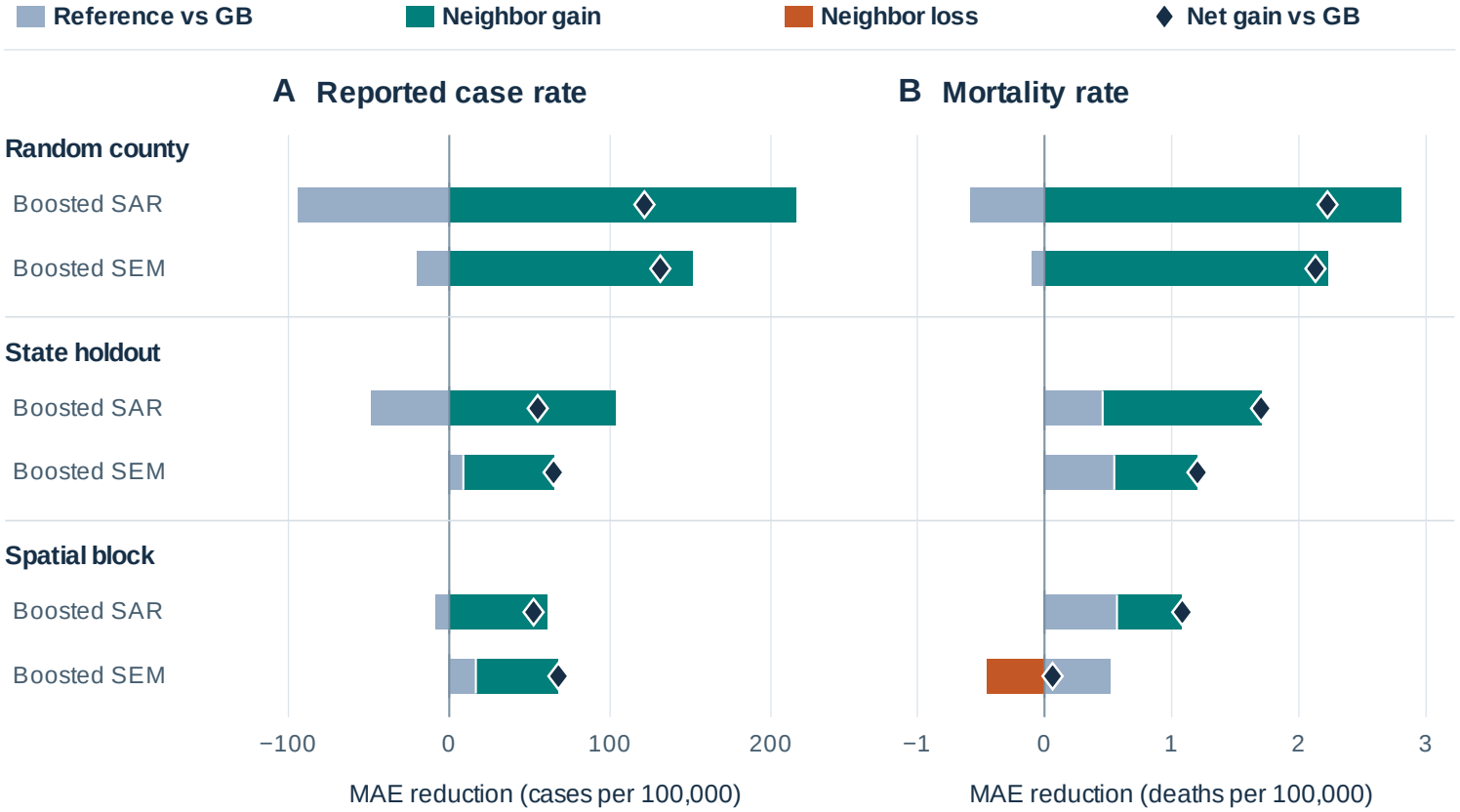
Decomposition of predictive gains relative to nonspatial gradient boosting. Diamonds show the reduction in mean absolute error from GB to the full spatial prediction. Blue bars compare GB with the reference prediction. Green and orange bars show how much neighborhood information reduced or increased error relative to that reference. The SAR reference uses the training mean of the transformed outcome. The SEM reference sets the residual correction to zero. All comparisons retain the fitted covariate functions of the respective spatial models. Results are expressed in cases (A) or deaths (B) per 100,000 residents.

To assess the value of observations available at prediction time [25], we held each boosted model fixed and changed only its neighborhood input. With equal weight assigned to each county, neighborhood information reduced MAE relative to the model’s own reference prediction in 11 of 12 comparisons (Eq. 7 and Table S6).

Under random county validation, MAE for the boosted SAR reference exceeded that of GB by 94.19 cases per 100,000. Replacing the training mean with the mean transformed rate of the six nearest training counties reduced MAE by 215.54. This more than offset the initial disadvantage and gave a net gain of 121.35 cases per 100,000.

For boosted SAR, the neighborhood gain fell to 103.67 under state holdout and 60.88 under spatial blocking. For boosted SEM, it fell from 151.47 to 56.11 and then to 51.34 cases per 100,000. Boosted SEM drew a smaller gain from its neighbors in every design, yet it achieved the lower final MAE in all three. The distinction was clearest for mortality (Fig. 5B). Under random county validation, neighborhood information reduced MAE by 2.81 deaths per 100,000 for boosted SAR and 2.23 for boosted SEM. Under state holdout, these gains fell to 1.25 and 0.65. Under spatial blocking, the two corrections had opposite effects. Local rates reduced MAE by 0.51 for boosted SAR, whereas local residuals increased it by 0.45 for boosted SEM.

Consider the mortality predictions from boosted SEM under spatial blocking. The full model improved on classical SEM (MAE 28.872 vs. 30.298) and narrowly outperformed GB (28.936). Without the local residual correction, however, its MAE was lower still at 28.419. The net gain over GB, expressed in deaths per 100,000, was

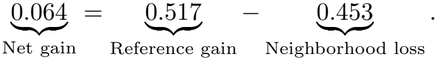

The residual correction offset 88% of the advantage already present in the reference prediction. Under MLE, it again offset most of the gain (0.558 of 0.617, Table S6). Random forest retained the lowest MAE at 25.722.

Even this average loss concealed substantial geographic variation. The residual correction reduced mortality MAE in three of the five spatial blocks. The losses in the remaining two outweighed those gains when we pooled all counties.

### 3.5 Geographic variation in neighborhood gains and sensitivity to population weighting

Under spatial blocking, neighborhood information reduced case-rate errors for both boosted models across much of Louisiana, Mississippi and Alabama. It increased errors for both in parts of Texas and California (Fig. 6A–B). The models also differed within some regions. In parts of North Dakota, local rates increased error for boosted SAR while local residuals reduced it for boosted SEM.

**Fig. 6.**
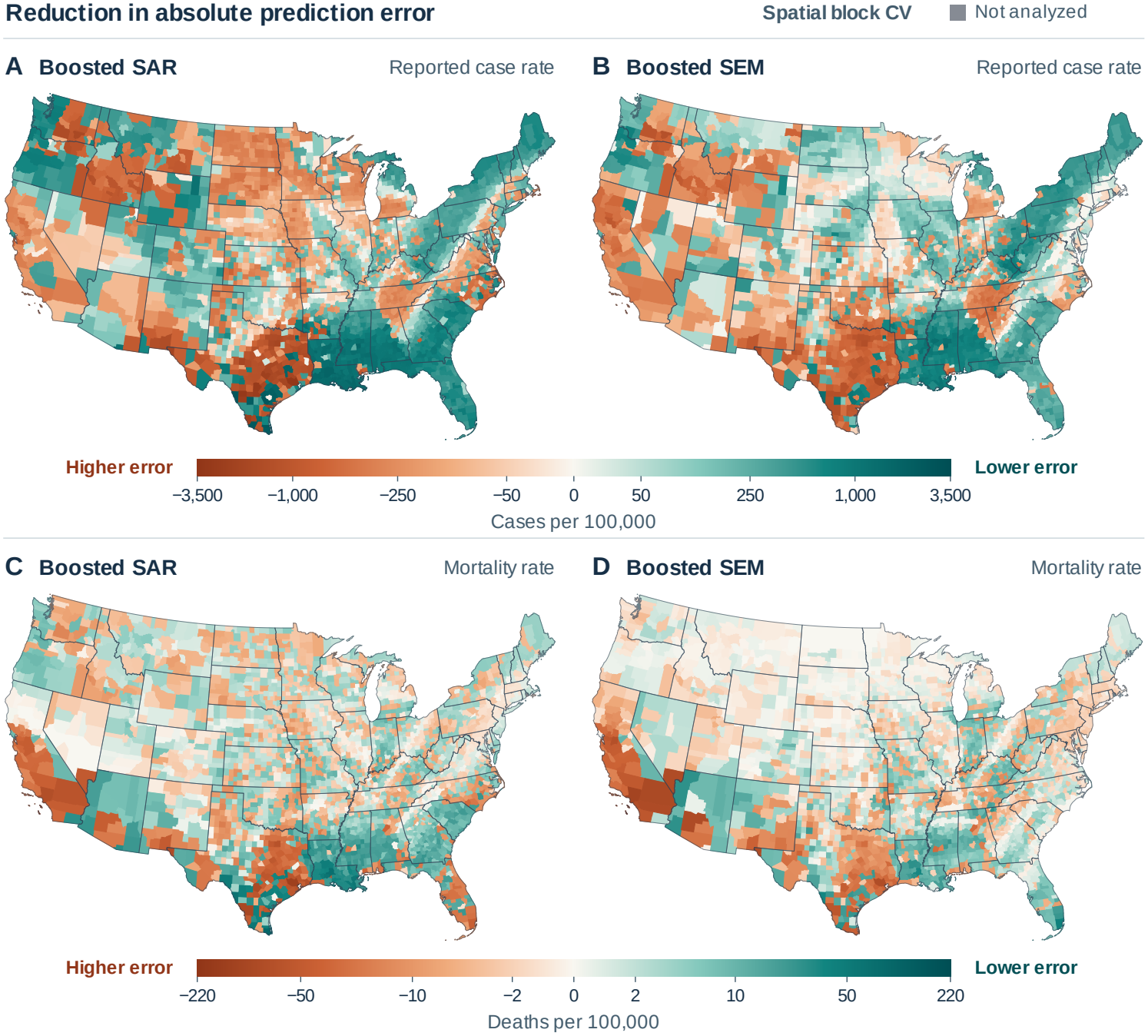
Geographic variation in the predictive value of neighborhood information. Colors show the absolute error of the reference prediction minus that of the full prediction for each held-out county under spatial block validation. Teal indicates lower error and orange indicates higher error after using neighborhood information. Panels A and B show reported case rates and panels C and D show mortality rates. Each outcome has its own scale per 100,000 residents. Figure S12a shows the direction of prediction adjustments, and Figs. S12b–c show neighborhood gains under the other validation designs.

Mortality gains were less uniform, even within regions where case-rate predictions improved. In Florida, for example, both models reduced case-rate errors across much of the state but increased mortality errors in parts of the peninsula (Fig. 6C–D).

Under spatial blocking, the value of neighborhood information varied with distance to the nearest training county. Among the 182 counties less than 50 km from a training county, neighborhood information reduced mortality MAE by 3.04 deaths per 100,000 for boosted SAR and 2.92 for boosted SEM. Among the 1,634 counties at least 300 km from the nearest training county, it increased mortality MAE by 0.79 and 1.73, respectively (Fig. S13).

The adjusted curves showed a similar initial decline in neighborhood gains for distances to the nearest and sixth-nearest training counties (Fig. S13). The longest distances had limited support across folds.

Under spatial blocking, neighborhood information reduced absolute prediction errors for both boosted models in 41.98% of counties for reported case rates and 37.80% for mortality. For mortality, the 1,174 counties where both models benefited accounted for only 22.09% of residents, whereas the 973 counties where neither benefited accounted for 45.15% (Table S10).

Across the three validation designs, population weighting reduced the number of positive neighborhood gains from 11 of 12 to 6 of 12 (Table S10).

Under spatial blocking, population weighting reversed the direction of neighborhood gains in three of four comparisons (Table 3). All four population-weighted gains were negative. For mortality, neighborhood information increased population-weighted MAE by more than 12 deaths per 100,000 for both models. For mortality, these losses persisted after omitting any single state or spatial block from scoring. For case rates, omitting certain states or spatial blocks reversed the direction of the neighborhood gains (Table S10).

**Table 3.**
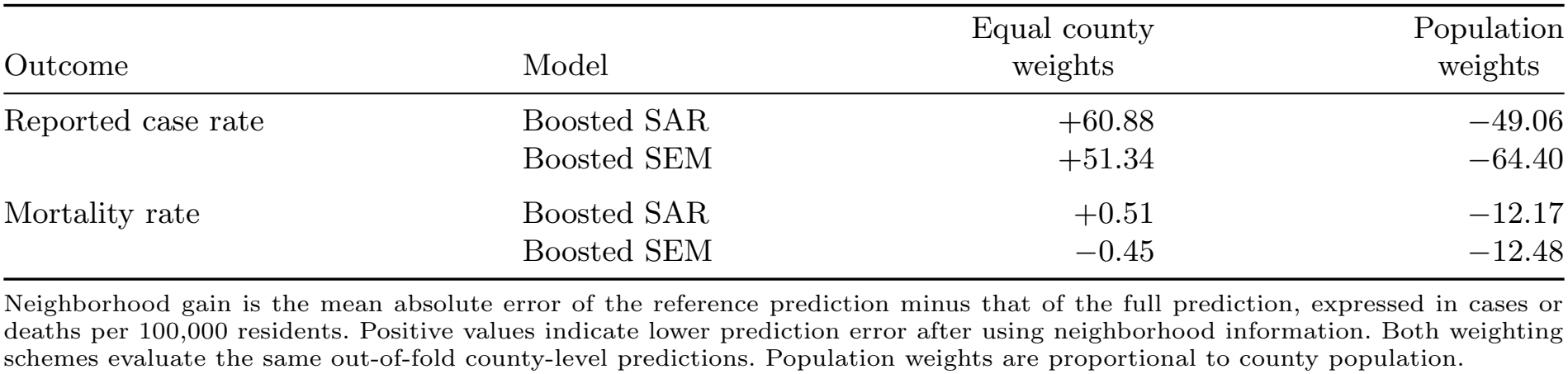
Neighborhood gains under equal county and population weighting in spatial block validation.

| Outcome | Model | Equal county weights | Population weights |
|---|---|---|---|
| Reported case rate | Boosted SAR | +60.88 | −49.06 |
|  | Boosted SEM | +51.34 | −64.40 |
| Mortality rate | Boosted SAR | +0.51 | −12.17 |
|  | Boosted SEM | −0.45 | −12.48 |

Neighborhood gain is the mean absolute error of the reference prediction minus that of the full prediction, expressed in cases or deaths per 100,000 residents. Positive values indicate lower prediction error after using neighborhood information. Both weighting schemes evaluate the same out-of-fold county-level predictions. Population weights are proportional to county population.

Population weighting also changed the comparison with GB for the mortality example in Section 3.4. Boosted SEM retained a lower MAE than classical SEM (74.43 vs. 99.16). Its small advantage over GB under equal county weighting, however, reversed. Population-weighted MAE was 74.43 for boosted SEM and 68.91 for GB (Table S3b).

### 3.6 Robustness analyses

Changing the neighborhood size from six to four or eight altered MAE by less than 2% for both boosted spatial models. For these two models, nested tuning changed MAE by at most 1.6%. The Yeo–Johnson transformation reduced MAE for both boosted spatial models in all 12 comparisons, with larger reductions for their classical counterparts (Figs. S3–S5). The geographically weighted models were particularly sensitive to hyperparameter selection under spatial blocking. For reported case rates, nested tuning reduced MAE from 8,306.6 to 832.9 for GWR and from 31,966.3 to 1,006.4 for GWRBoost (Fig. S6). The extreme predictions under fixed settings occurred in counties with precipitation values beyond the range of their local training samples.

When concurrent case rates were available for the held-out counties, including them as an additional predictor reduced mortality MAE in all three designs. Under spatial blocking, the reduction reached 16.0% for boosted SAR and 17.6% for boosted SEM (Fig. S8).

Neighborhood gains differed by observed disease burden. Under spatial blocking, local information reduced mortality MAE by 11.99 deaths per 100,000 for boosted SAR and 4.27 for boosted SEM among the 383 counties at or above the training fold’s 90th percentile for mortality. Below this threshold, MAE increased by approximately 1.1 for both models (Table S7).

Among the 543 counties reporting no deaths, the residual correction in boosted SEM reduced MAE by 0.54 deaths per 100,000. In counties reporting at least one death, it increased MAE by 0.66 (Fig. S14). Excluding counties outside the training covariate ranges or those with predictions clipped at zero preserved the direction of the overall mortality gains (Tables S8–S9). With equal county weights, however, omitting a single spatial block from scoring could reverse the direction of the mortality gain for either boosted spatial model (Table S10).

## 4 Discussion

For reported COVID-19 case rates, boosting produced its largest gains over classical spatial regression precisely where neighboring observations contributed least to prediction. Both findings emerged when we withheld entire geographic regions. Prediction errors increased for every model, but the classical spatial models lost more accuracy than their boosted counterparts. The benefits of flexible regression and the benefits of using nearby observations at prediction time can therefore move in opposite directions.

### 4.1 Predictive benefits of boosting in spatial regression

Boosted SAR and boosted SEM reduced mean absolute error relative to their classical counterparts in all 12 primary comparisons (Fig. 3). The advantage persisted when we used maximum likelihood estimation throughout (Tables S5a–b). Nonspatial gradient boosting (GB) also improved on ordinary least squares. In most paired comparisons, this reduction in error exceeded the gain from boosting within the corresponding spatial model (Table S4). The benefits of flexible fitting extended across all three regression structures.

The predictive gains from boosting also depended on the outcome transformation. Although the Yeo–Johnson transformation reduced MAE for both boosted spatial models, it reduced MAE even more for their classical counterparts in all 12 comparisons (Fig. S3). Boosting retained an advantage in 10 of these comparisons. The two exceptions involved SEM under random county validation. Thus, the additional predictive value of flexible covariate relationships depended partly on the scale used to model the outcome. The availability of spboost provides a common computational framework for fitting nonlinear SAR and SEM models [13, 14]. We used this framework to evaluate both models in county-level disease mapping under different patterns of geographic coverage. This application also allowed us to examine whether improvements over classical spatial regression were accompanied by greater predictive gains from neighboring observations.

Population density illustrates what this flexibility allowed. Under spatial blocking, the fitted case-rate curves rose steeply at low population densities and flattened near the median (Fig. S11a). For mortality, the upper part of the density curve rose more steeply in GB than in either boosted spatial model (Fig. S11b). All three models used the same spline specification. Their differences illustrate how the fitted relationship with a county characteristic can change when the model also represents spatial dependence. The curves alone cannot quantify how much population density contributed to the gain in predictive accuracy.

The evidence for improvement was stronger for case rates than for mortality. One possible explanation is the sparsity of reported deaths. Across the study counties, 543 reported no deaths and only 10 reported no cases. In a county of 5,000 residents, a single death changes the mortality rate by 20 per 100,000. Small-area mortality rates can therefore be unstable [36]. This variability may make modest predictive gains harder to distinguish from differences in the composition of the counties evaluated.

Adding the concurrent case rate improved mortality predictions in every validation design (Fig. S8). Local case reports may carry information about the extent of the epidemic that demographic and socioeconomic characteristics alone cannot supply. Their usefulness depends on whether case reports are available for the counties whose mortality is being estimated.

### 4.2 Interpreting smaller estimates of spatial dependence

When neighboring counties share similar characteristics, a misspecified linear relationship can leave spatial structure in the errors [8]. A boosted spline may capture some of that variation. Early stopping also regularizes the fitted functions and may influence how much variation the spatial term captures [10, 37]. In a recent preprint, Geniaux described a related problem in which a smooth function of geographic coordinates competes with an autoregressive term [13]. Our models included no smooth surface over geographic coordinates. In this application, the measured county characteristics themselves may share information with the spatial term.

The estimation procedure affected the magnitude of the coefficient differences (Fig. 4). With closed-form estimation for the boosted models, all 60 coefficient estimates fell below their classical counterparts. Using maximum likelihood for both members of each pair narrowed every absolute difference. Even so, 59 of 60 boosted estimates remained smaller. The largest corresponding change in pooled MAE was only 2.07% (Fig. S9). Similar predictive accuracy was therefore compatible with different estimates of spatial dependence. The true spatial parameters are unknown, so these comparisons cannot establish which estimates were closer to them.

### 4.3 What explicit spatial structure adds to prediction

Random forest achieved the lowest MAE in five of six settings, and XGBoost outperformed both boosted spatial models for mortality (Table 2). Under spatial blocking, both boosted spatial models had negative predictive *R*^2^ for mortality. For each model, the sum of squared prediction errors exceeded the total sum of squared deviations from the pooled observed mean (Table S3b). These findings make random forest a strong benchmark when predictive accuracy is the primary objective.

Previous work with geographical random forests has shown how the importance of demographic, socioeconomic and health characteristics varies across US counties in analyses of COVID-19 mortality [21]. Our analysis addressed a complementary question. Once a model has learned the relationships between county characteristics and disease rates, how much does it gain from consulting nearby reports?

Boosted spatial regression preserves an explicit representation of spatial dependence while accommodating nonlinear covariate relationships [13, 14]. Classical SAR and SEM also allow the neighborhood term to be examined separately. The GB, random forest and XGBoost models fitted here had no corresponding input at prediction time. Other approaches, including spatial random forests and Gaussian process boosting, also combine flexible regression with spatial dependence [38, 39]. With boosted SAR and SEM, we could specify which information a county received from its neighbors and measure how that information changed its prediction error.

Consider six neighboring counties whose mean transformed mortality rate exceeds the training mean. Suppose their mortality rates are nevertheless lower than expected from their county characteristics. With positive spatial coefficients, boosted SAR adjusts its prediction upward from the training-mean reference. Boosted SEM adjusts downward because the neighboring residuals are negative. The same reports can therefore support opposite adjustments. Whether either adjustment helps depends on the direction and magnitude of the error it is trying to correct.

The mortality example under spatial blocking illustrates the value of holding the fitted model fixed (Fig. 5). Judging by pooled MAE alone, boosted SEM and GB were nearly tied. That small difference concealed two opposing contributions. The local residual correction offset 88% of the advantage already present in the boosted SEM reference prediction. Removing the correction preserved the covariate functions learned during spatial fitting. Refitting the model without spatial dependence could have changed those functions as well. The within-model comparison isolated the contribution of local information at prediction time. The average loss also concealed geographic variation. The residual correction improved mortality predictions in three of the five spatial blocks, but the losses in the remaining two outweighed those gains.

The size of a neighborhood gain also depends on the reference and the prediction rule [25]. Boosted SAR gained more from local case rates than boosted SEM gained from local residuals in every design. Yet boosted SEM achieved lower final MAE in all three. The larger gain for SAR partly reflects its less accurate reference prediction. Comparing neighborhood gains alone would therefore give an incomplete account of the relative performance of the two spatial models.

### 4.4 Geographic coverage and the choice of prediction target

An isolated gap in public health surveillance and a reporting gap across an entire region call for different validation designs (Fig. 2) [23, 24]. In the primary analysis, both boosted models used the six nearest training counties. Under spatial blocking, however, more than half of the test counties had no training county within 300 km.

The pooled out-of-fold prediction errors showed stronger spatial autocorrelation under spatial blocking, particularly for reported case rates (Fig. S10). Nearby test counties may share similar prediction errors even when the observations available for spatial correction lie far outside the held-out region. Spatial clustering of prediction errors alone therefore provides limited guidance on whether the available neighborhood information will improve prediction.

The maps show where neighborhood information helped (Fig. 6). The evaluation weights determine how much each county contributes to the overall gain. Consider a mortality rate prediction that misses by 10 deaths per 100,000. The implied count is off by one death in a county of 10,000 residents and by 100 in a county of one million. Equal county weights give these two rate errors the same importance. Population weighting gives the second 100 times as much influence. For a fixed set of counties, minimizing population-weighted MAE in rates is equivalent to minimizing the sum of absolute errors in the implied county counts. Both measures evaluate county-level predictions.

Under spatial blocking, population weighting reversed the sign of three of the four neighborhood gains (Table 3). With equal county weights, omitting one block from scoring could reverse the sign of either model’s mortality gain. With population weights, the correction increased mortality MAE for both models after every single-state and single-block omission (Table S10).

Population weighting also reversed boosted SEM’s small advantage over GB for mortality while preserving its advantage over classical SEM (Table S3b). The preferred model may therefore depend on whether a surveillance program prioritizes accuracy in county rates or in local disease counts.

### 4.5 Limitations and future research

This study builds on a county-level database previously used to examine geographic variation in reported COVID-19 cases [6]. We extended that analysis to mortality and to out-of-sample prediction under different geographic validation designs. Independent applications to other populations and disease outcomes are needed to assess the generalizability of our findings.

The cross-sectional analysis covered March through September 2020. Case ascertainment changed during 2020, and the share of excess deaths assigned to COVID-19 varied geographically [40, 41]. We withheld observed county rates to simulate gaps in reporting during that period. Forecasting future disease burden would require validation in later periods. The spatial terms cannot establish disease transmission between counties or identify causal effects.

All eight primary models underestimated both case and mortality rates on average. Direct back-transformation from the logarithmic scale may have contributed to this pattern because it does not generally recover the conditional mean on the original scale [42]. Our primary evaluation criterion was the mean absolute error of county-level rate predictions. Applications requiring estimates of aggregate disease burden would need further assessment of calibration and potential retransformation corrections. We used one partition per validation design. The state-level bootstrap held predictions fixed, so its intervals omit variation from refitting models or redrawing geographic boundaries. Geographic separation also changed with regional composition. The distance analysis therefore cannot establish a general cutoff for using neighborhood information.

The spatial models had access to nearby training outcomes or residuals at prediction time. Comparisons with nonspatial models consequently reflect differences in both model fitting and information availability. We also identified high-burden counties using their observed outcomes (Table S7). Applying that finding prospectively would require a way to identify those counties in advance.

Repeating validation across partitions and surveillance periods could show whether the same regions consistently benefit from neighboring reports. Simulations with known spatial parameters could separate the effects of nonlinear fitting, early stopping and estimation. A practical next step is to test whether gradually shrinking the neighborhood correction toward its reference as distance increases would improve prediction. Such a rule should be learned within training folds and evaluated in new regions.

## 5 Conclusions

Boosted SAR and boosted SEM improved predictions of reported COVID-19 case and mortality rates relative to classical spatial regression across all three validation designs. The evidence was stronger for case rates. Random forest achieved the lowest mean absolute error in five of six settings. The boosted spatial models made it possible to identify when neighboring reports improved a prediction and when they made it worse.

For case rates, the largest gains from boosting coincided with the smallest gains from neighboring reports.

Under spatial blocking, neighborhood information increased population-weighted MAE for both boosted models and both outcomes. For mortality, this finding persisted after omitting any single state or spatial block from scoring. For case rates, the direction of the effect depended on which regions were included.

For public health surveillance, we recommend evaluating the neighborhood correction directly. This requires comparing full and reference predictions from the same fitted model. The validation design should reflect where reports are likely to be missing. The evaluation weights should reflect whether the priority is accuracy across counties or accuracy in the implied local disease counts.

## Data Availability

This study used exclusively publicly available, aggregated county-level data that were available prior to the initiation of the study.
The original COVID-19 dataset is publicly available through Figshare:
https://doi.org/10.6084/m9.figshare.12986069
Additional county-level climate data are publicly available from the NOAA National Centers for Environmental Information:
https://www.ncei.noaa.gov/access/monitoring/climate-at-a-glance/county/mapping
No individual-level records or personally identifiable information were accessed or analyzed.

## List of Abbreviations

CFE: Closed-form estimation
COVID-19: Coronavirus disease 2019
CV: Cross-validation
GB: Gradient boosting
GDP: Gross domestic product
GWR: Geographically weighted regression
GWRBoost: Geographically weighted gradient boosting
ICU: Intensive care unit
MAE: Mean absolute error
MLE: Maximum likelihood estimation
OLS: Ordinary least squares
RF: Random forest
RMSE: Root mean squared error
RMSLE: Root mean squared logarithmic error
SAR: Spatial autoregressive model
SEM: Spatial error model
US: United States
WMAE: Population-weighted mean absolute error
XGBoost: Extreme gradient boosting

## Supplementary Information

**Additional file 1 (.pdf). Supplementary tables and figures for the county-level COVID-19 analysis.**

Tables S1–S10 and Figures S1–S14 describe the study variables, model specifications, hyperparameter settings and predictive performance across validation designs. They also provide additional analyses of spatial dependence, nonlinear covariate relationships, neighborhood contributions, geographic variation and robustness to alternative modeling assumptions.

## Declarations

Not applicable.

### Ethics approval and consent to participate

Not applicable. This study used only publicly available data aggregated at the county level. No individual participants were recruited, and no personally identifiable information was accessed or analyzed.

### Consent for publication

Not applicable.

### Availability of data and materials

The original county-level COVID-19 dataset is publicly available from Figshare [43]. The data sources and compilation procedures are described by Haratian et al. [26]. Additional county-level temperature and precipitation data are available from the NOAA National Centers for Environmental Information [27].

The processed data for 3,106 counties, cross-validation assignments, out-of-fold predictions, and R code for model fitting, evaluation and visualization are maintained in the project repository at https://github.com/yzb0010/county-spatial-boosting.

### Authors’ contributions

YB designed the study, performed the statistical analyses, prepared the figures and drafted the manuscript. TDL collected the data. HPH processed the data for analysis. MM and PG contributed to discussions of the study design. YZ, TJ, YW and ZW reviewed and edited the manuscript. All authors read and approved the final manuscript.

## Acknowledgements

Not applicable.

## Use of artificial intelligence

The authors used ChatGPT (OpenAI) for limited assistance with manuscript preparation and technical tasks. The authors reviewed all content and take full responsibility for the work.

